# Wearable processing shapes NHANES sleep estimates Compared with *GGIR*, the CDC-reported *SWaN* algorithm lengthens sleep duration and reverses established age-related trends

**DOI:** 10.64898/2026.12.04.26369717

**Authors:** Mark É Czeisler

## Abstract

How much do sleep-processing methods influence sleep duration in the National Health and Nutrition Examination Survey (NHANES)? A recent study compared accelerometer data to mortality records in both the UK Biobank and NHANES, finding that sleep extension partly attenuated the higher mortality associated with sleep restriction. Surprisingly, the mean sleep duration was 1.5 hours longer in NHANES than UK Biobank. Here, I compare sleep-wake estimates from the same raw accelerometer data from NHANES using the algorithms used for the CDC-reported NHANES estimates (*SWaN*) versus the UK Biobank estimates (*GGIR*). Overall, sleep durations by *SWaN* were 1.6 hours longer than *GGIR* and exceeded 2 hours among adults aged ≥65, among whom the average sleep duration was 8.4 ± 1.4 versus 6.3 ± 1.4 hours, respectively. Sleep durations differed between algorithms by more than 30 minutes for 82.9% of participants and by more than 60 minutes for 62.3%. Differential classification of sleep resulted in different assignments to one of the five sleep restriction-rebound patterns that comprised the primary exposure in prospective mortality analyses, as only 52.1% of participants were assigned the same pattern (Cohen’s kappa = 0.16). Cox proportional hazards regression models revealed algorithmic dependence of the strength and direction of associations between sleep restriction-rebound patterns and all-cause mortality. These findings suggest that the CDC-reported NHANES estimates should not be interpreted as directly comparable with estimates from other cohorts without accounting for the processing method. Consistent classification is essential for evaluating whether wearable-derived sleep patterns and their associations replicate across populations.

## INTRODUCTION

Wearable devices enable passive, longitudinal recordings of physiologic signals in real-world, free-living persons at scale [1]. These recordings are of particular value in the fields of sleep and chronobiology, in which high fidelity signals corresponding to episodes of and transitions between sleep, rest, and activity provide insights into temporal behavioral dynamics beyond those afforded by self-reported or rest-activity rhythms recorded by traditional methods (e.g., polysomnography) [2].

Widespread availability and adoption of wearables have also revealed limitations of the current state of wearable research, including selection bias in individuals represented in wearable research and methodological heterogeneity and errors across the sensing (e.g., raw data non-capture), processing (e.g., misclassification of sleep and wake by processing algorithms), and post-processing (e.g., data interpretation) stages.

As of 2022, 44.5% of nearly 24,000 surveyed U.S. adults reported wearable ownership [3].

Higher annual income and educational attainment were the strongest predictors of wearable ownership, which was also associated with younger age, female sex, and urban residence. Self-rated health status was also strongly predictive, as individuals with very poor self-rated health had 70% lower odds of wearable ownership than individuals of excellent self-rated health. Similar biases exist in biomedical research. In the UK Biobank [4] and All of Us Research Program [5] prospective cohorts, the overall samples exhibit selection biases including healthy volunteer bias [6,7], which are amplified in the wearable sub-samples [8–10].

The combination of sampling and methodological differences in wearable research underscores the value of independent replication. For example, in a study of the association between sleep timing and duration and next-day physical activity, replication of the analysis in two samples showed directionally concordant findings in both samples, with stronger associations in the sample of subscribers to a wearable health tracker technology company (Whoop, Inc., Boston, Massachusetts, USA) than a larger, more demographically diverse sample of U.S. adults [11].

In 2026, Li et al. presented robust epidemiological evidence and advances the science on catch-up sleep through analyses of sleep restriction-rebound patterns [12]. Using a framework with five sleep restriction-rebound patterns that permitted restriction and rebound outside the conventional weekday sleep deficiency and weekend sleep extension phenotype (Li et al. Fig 1.), the authors investigated sleep-wake data from weeklong accelerometer recordings and linked mortality records in two independent cohorts (UK Biobank N = 85,618; National Health and Nutrition Examination Survey [NHANES] N = 4,586). Inclusion of NHANES was a particular strength, as the Centers for Disease Control and Prevention (CDC)’s NHANES is one of the most representative sources of wearable-derived activity data currently available, collected through standardized wrist-worn accelerometers provided to participants selected through a nationally representative, multistage probability sample [13].

**Fig. 1.**
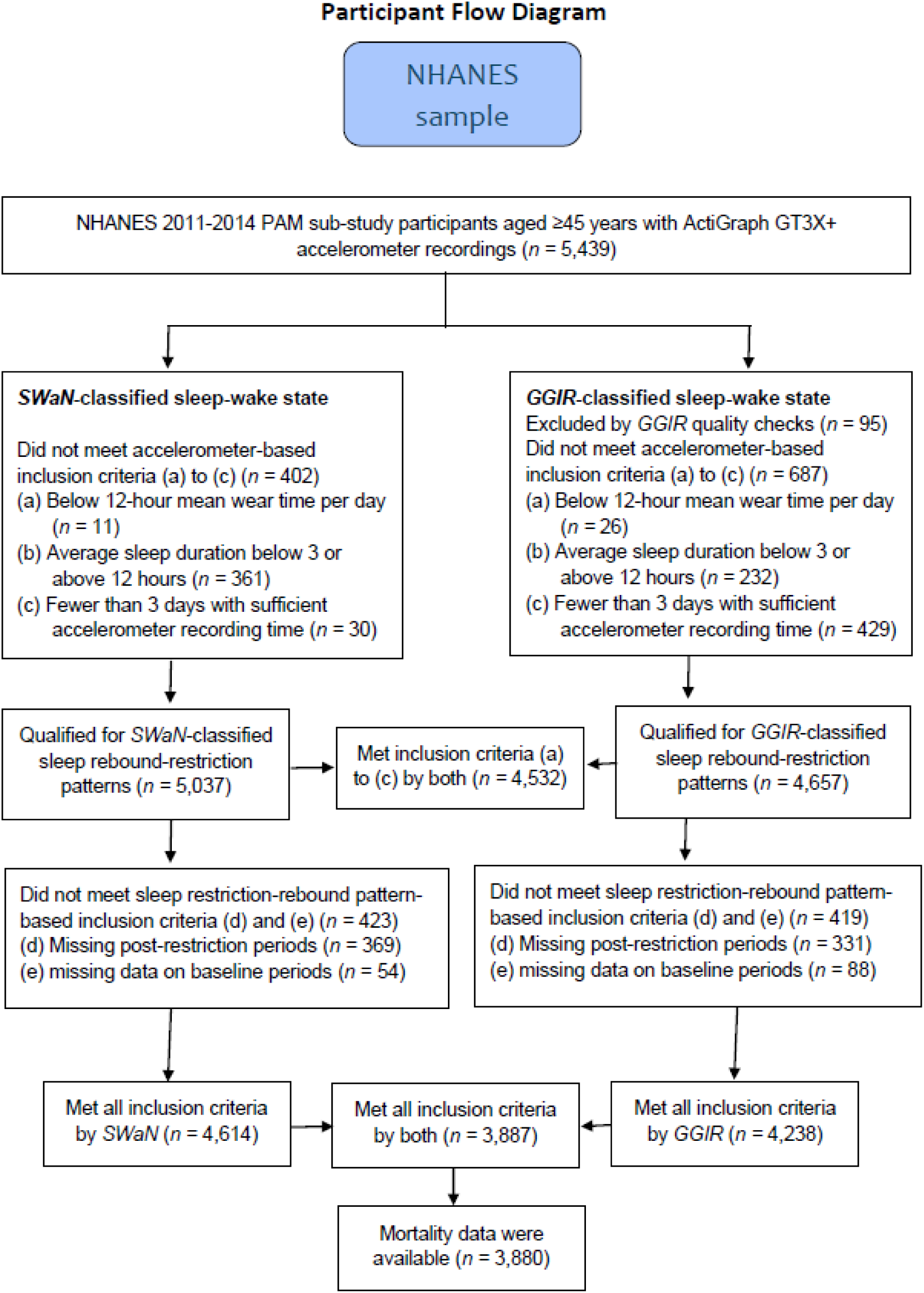
Participant flow diagram using *SWaN*-classified and *GGIR*-classified sleep. Participant flow began from 19,931 participants who completed interviews for the 2011-2014 NHANES physical activity monitor (PAM) component. Of these, 5,439 were aged ≥45 years and wore accelerometers. Inclusion criteria matched those outlined by Li et al. [12]. Inclusion criteria were equal across algorithms except for an additional set of pre-processing quality checks by *GGIR* prior to sleep-wake classification [18], which excluded 95 of 5,439 (1.7%) participants.

While the authors concluded that the catch-up and mortality associations were replicated across cohorts, there was a surprising discrepancy in reported sleep durations between the UK Biobank and NHANES cohorts (mean ± SD 6.4 ± 1.0 hours versus 7.9 ± 1.5 hours, respectively). With similar inclusion criteria, the UK Biobank and NHANES cohorts analyzed by Li et al. [12] are similar in age (mean ± SD 61.8 ± 7.8 versus 60.5 ± 10.4 years, respectively) and sex (percent male 43.5% versus 45.3%). The demographic similarities made the 1.5-hour difference in average sleep duration garner attention, as NHANES participants reportedly slept nearly 25% longer than UK Biobank participants. Equally unexpectedly, Supplementary Fig. 21 [12] shows that a substantial portion of NHANES participants slept over 10 hours on average, whereas very few if any UK Biobank participants exceeded this threshold. There is also cross-cohort divergence in sleep gradients with age. Individual and group-level sleep duration among UK Biobank participants is longest among participants aged <50 years and *decreases* linearly with age (Supplementary Fig. 28 [12]), whereas the opposite is observed among NHANES participants, whose sleep duration is shortest among participants aged <50 years and *increases* linearly with age (Supplementary Fig. 29 [12]).

Differences in the magnitude and direction of sleep durations across cohorts are relevant to Li et al. [12] because classification of sleep restriction-rebound patterns depends on nychthemeral and average sleep durations. Understanding whether cross-cohort sleep differences relate to biological, sociocultural, or methodological differences (e.g., sampling, processing, post-processing) is therefore critical.

One methodological choice by Li et al. [12] was the decision to use different algorithms to classify sleep-wake data across cohorts. For UK Biobank participants, the authors processed raw accelerometer data using the open-source *GGIR* algorithm [14]. For NHANES participants, the authors relied on pre-processed sleep-wake estimates using the open-source Sleep-Wake and Non-wear (*SWaN)* algorithm [15,16]. In contrast, when Freeman et al. [17,18] used *GGIR* to process raw accelerometer data in NHANES, they found that sleep durations among adults aged ≥40 years were 6.1-6.3 hours (Freeman et al. [18] Table 2) and sleep duration *decreases* with age (Freeman et al. [18] Fig. 2), findings consistent with *GGIR*-classified accelerometer data in the UK Biobank cohort reported by Li et al. [12] and providing insight to the implications of algorithm selection.

**Fig. 2.**
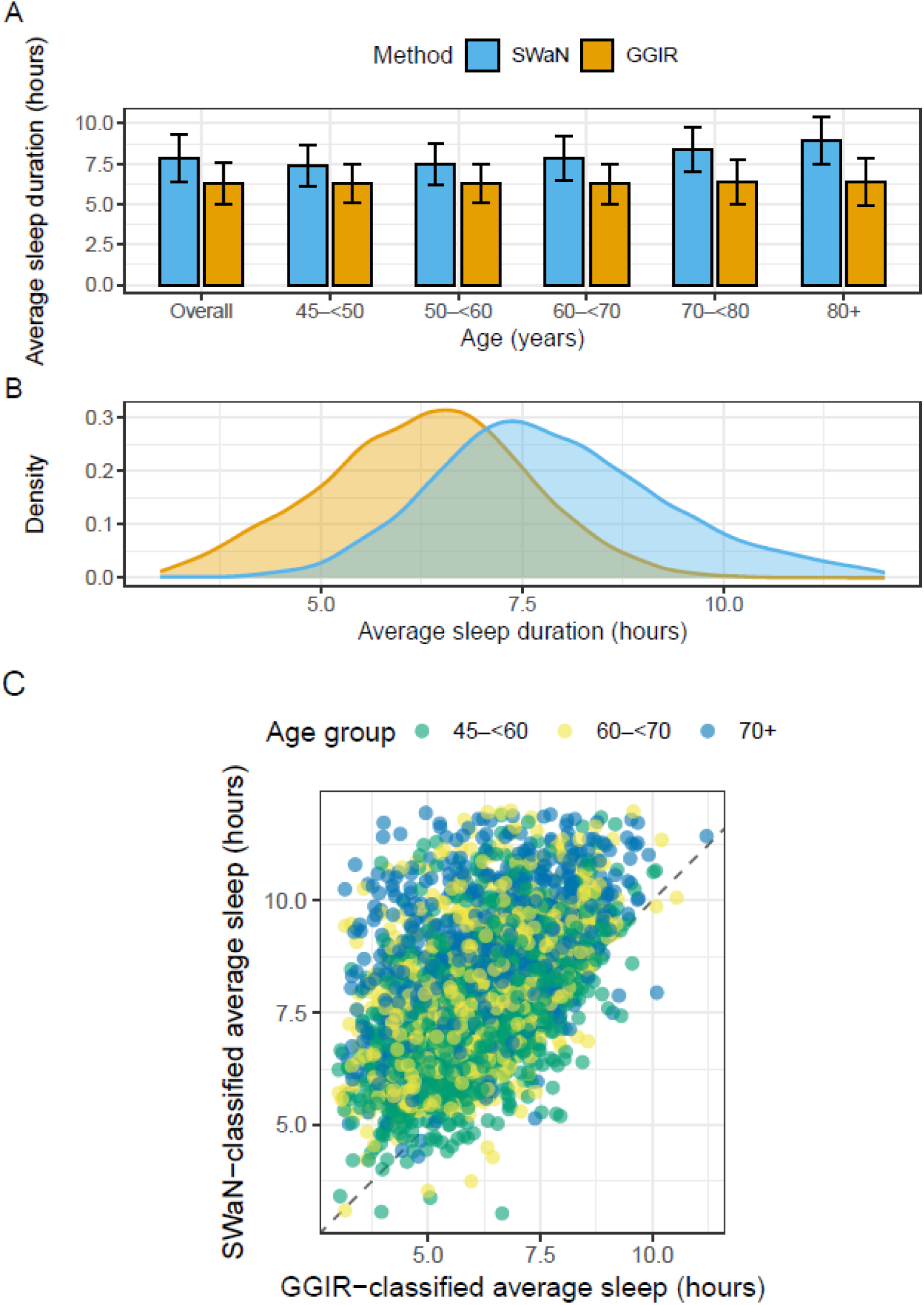
Sleep durations among NHANES participants (N = 3,887) from *SWaN*-classified and *GGIR* classified sleep. (A) Average sleep durations in hours among NHANES participants (N = 3,887) who met all inclusion criteria for both *SWaN*-classified (blue) and *GGIR-*classified (orange) sleep. Averages are presented in the overall cohort and stratified by age. Averages are presented with standard error bars. **(B)** Smoothed proportions of NHANES participants (N = 3,887) by average sleep duration for both *SWaN*-classified (blue) and *GGIR-*classified (orange) sleep. **(C)** Paired participant-level average sleep duration as classified by *SWaN* versus *GGIR*, color-labeled by age group (45 to <60 years = green; 60 to <70 years = yellow; ≥70 years = blue). The dashed line signifies equivalence between *SWaN* and *GGIR* sleep.

Here, I evaluated the effects of using the *SWaN*-classified [15] versus *GGIR*-classified sleep-wake data [17] on Li et al.’s NHANES replication analysis in multiple ways. First, using the same inclusion criteria (age ≥45 years, ≥12 hours daily valid wear time, average sleep duration 3-12 hours, and ≥3 days with accelerometry), analytic samples were created using each algorithm. Second, sleep restriction-rebound patterns were classified using each algorithm and applied to finalize analytic samples using pattern-informed exclusion criteria (missing data on post-restriction intervals despite having valid restriction data and missing habitual sleep data). Among participants who met inclusion criteria for both algorithms—who represent participants with the highest quality data to optimize comparisons— summary sleep statistics and cross-algorithm concordance in sleep restriction-rebound pattern assignment were calculated. Finally, I compared prospective associations between sleep restriction-rebound patterns assigned by each algorithm and all-cause mortality.

## METHODS

### Objectives

Effects of using *SWaN*-classified versus *GGIR*-classified sleep-wake data in the NHANES cohort were assessed across four objectives. First, to compare analytic samples that met the same accelerometer-based inclusion criteria (age ≥45 years, ≥12 hours daily valid wear time, average sleep duration 3-12 hours, and ≥3 days with accelerometry) using each algorithm. Second, to compare assignments of sleep restriction-rebound patterns were classified using each algorithm, plus the resulting pattern-informed exclusion criteria (missing data on post-restriction intervals despite having valid restriction data and missing habitual sleep data). Third, to compare summary sleep statistics and cross-algorithm concordance in sleep restriction-rebound pattern assignments. Fourth, and finally, to estimate associations between sleep restriction-rebound patterns assigned by each algorithm and mortality.

### Study design

Accelerometer data were ascertained from the NHANES physical activity monitor (PAM) component, an NHANES sub-study that recruited participants to wear ActiGraph model GT3X+ (Actigraph Corp, LLC, Pensacola, Florida, US) devices during 2011-2014. NHANES recruits multi-stage probability samples weighted to represent the civilian, non-institutionalized US population [7,13].

### *SWaN* and *GGIR* algorithms

*SWaN* is an open-source algorithm designed to predict states of wake wear, sleep wear, or non-wear data [16]. The algorithm implements a trained machine-learning classifier to movement and wrist-orientation features derived from 30-second raw accelerometer windows, followed by heuristic temporal smoothing, resulting in state classification as wake wear, sleep wear, non wear, or unknown. *SWaN*-classified NHANES accelerometer data are presented by the CDC’s NHANES. *GGIR* is an open-source R-package designed to process multi-day accelerometer data for behavioral research, tailored to physical activity, sleep, and circadian rhythms [14,41–43]. *GGIR* uses Heuristic algorithm looking at Distribution of Change in Z Angle (HDCZA), an algorithm designed to identify changes in wrist accelerometer z-angle corresponding to sleep windows. For this analysis, *GGIR* (version 3.0.0) processing of raw NHANES accelerometer files were made available by Freeman et al. [18] on DataLumos [17].

### Objective One: sample selection

To match the sample selection criteria employed by Li et al. [12], analyses were restricted to a subsample of 5,439 NHANES participants aged 45 years and older who wore the ActiGraph model GT3X+. Additional quality control criteria were applied to exclude participants who had (a) valid daily wear time less than 12 h, (b) short (<3 h) and long (>12 h) average sleep duration, and (c) less than 3 days of valid accelerometer wear. Quality control criteria based on sleep restriction-rebound patterns were reserved for Objective Two to preserve participants for comparisons.

### Objective Two: sleep restriction-rebound patterns

Sleep restriction-rebound patterns were assigned following the approach by Li et al [12]. Briefly, sleep restriction was defined as an average cumulative sleep loss of 2.5–3.5 h relative to a participant’s “sleep need” (the greater of value between an individual’s average sleep duration and the average sleep duration of individuals in the same age and sex category), and severe sleep restriction was defined as cumulative sleep losses exceeding 3.5 h. Sleep rebound was defined as average extra sleep more than 0 h relative to individual sleep need across post-restriction periods. Sleep restriction-rebound patterns were categorized into five groups: regular sleep (no restriction or post-restriction periods), sleep restriction without rebound, sleep restriction with rebound, severe sleep restriction without rebound, and severe sleep restriction with rebound. Following sleep restriction-rebound pattern assignment, pattern-dependent quality control criteria were applied to exclude participants who had (d) missing data on post-restriction periods despite having valid data on restriction periods, or (e) missing data on baseline periods.

### Objective Three: summary sleep statistics and cross-algorithm concordance

*SWaN*-classified and *GGIR*-classified sleep was characterized using summary statistics including mean ± SD and medians ± IQR. Similar to Li et al. [12], participants were also stratified into 36 age categories (single-year groups from 45 to 80 years and older). Cohen’s kappa and a stacked bar chart were used to assess and visualize between-algorithm agreement in sleep restriction-rebound pattern.

### Objective Four: prospective associations between sleep restriction-rebound patterns and mortality

Associations between sleep restriction-rebound patterns assigned by each algorithm and mortality were performed in the sample that met all inclusion criteria using both algorithms and characterized in multiple ways. First, incidence of all-cause mortality was plotted using Kaplan-Meier curves stratified by sleep restriction-rebound patterns. Second, Cox proportional hazards regression models were used to estimate the rate of all-cause mortality associated with each sleep restriction-rebound pattern. Models were adjusted for age (continuous, modeled using restricted cubic splines with knots placed at the 10^th^, 50^th^, and 90^th^ percentiles), sex, and combined race and ethnicity. Mortality replication analyses using NHANES were weighted following the NHANES Analytic Guidelines [44]. Third, as an exploratory analysis, participants were cross-classified to combined *SWaN*- and *GGIR*-assigned sleep restriction-rebound patterns. Within each cross-classification group, mortality percentages were calculated and displayed as a heatmap, with darker shading reflecting higher mortality.

### Statements on ethical considerations and use of artificial intelligence

The National Center for Health Statistics (NCHS) Ethics Review Board (ERB) ensures that research involving human participants protects the rights and welfare of study participants and conforms to U.S. federal regulations [45]. Written informed consent was obtained from all NHANES participants, who also received financial compensation for their participation. GPT versions 5.6 to 6.0 Luna, running in the Harvard AI Sandbox, was used to review, revise, reformat, and in some cases write code used to perform analyses, and to review the manuscript text for grammatical correctness and clarity.

## RESULTS

Consistent with Li et al. [12], inclusion criteria were applied to the 5,439 participants aged 45 years and older who had completed ActiGraph GT3X+ accelerometer recordings as part of the 2011-2014 NHANES PAM sub-study. The initial inclusion criteria (≥12 hours daily valid wear time, average sleep duration 3-12 hours, and ≥3 days with accelerometry) produced samples of 5,037 (*SWaN*-classified, mean ± SD age 61.9 ± 10.7 years, 47.5% male) and 4,657 (*GGIR*-classified, mean ± SD age 62.0 ± 10.7 years, 47.9% male) participants, of whom 4,532 were in both cohorts. Sleep restriction-rebound patterns excluded 423 (8.4%) and 419 (9.0%) participants, respectively. Overall, 3,887 participants met all inclusion criteria and comprised the analytic sample for summary sleep statistics and sleep restriction-rebound patterns. Mortality data were available for 3,880 participants, of whom 478 died during the follow-up interval (range = 0.17-9.25 years). **Fig. 1**. shows a complete participant flow diagram.

### Summary sleep characteristics (*n* = 3,887)

Summary sleep characteristics are shown in **Fig. 2**. *SWaN*-classified and *GGIR*-classified sleep differed in means ± SD (7.9 ± 1.4 versus 6.3 ± 1.3 hours, respectively) and medians ± IQR (7.7 ± 6.9-8.8 versus 6.3 ± 5.4-7.1 hours, respectively). Differences were more pronounced among adults aged ≥65 years (*n* = 1,501), attributable to disproportionately longer *SWaN*-classified sleep. Mean sleep durations among adults aged 45-65 (*n* = 2,386) were 7.5 ± 1.3 versus 6.2 ± 1.2 hours, respectively. By comparison, mean sleep durations among adults aged ≥65 years were 8.4 ± 1.4 versus 6.3 ± 1.4 hours, respectively.

Overall, pairwise comparisons revealed that sleep durations by *SWaN* were 1.58 ± 1.38 hours longer than those by *GGIR* (*p* < 0.0001). Sleep durations differed between algorithms by more than 30 minutes for 82.9% of participants and by more than 60 minutes for 62.3%.

### Sleep restriction-rebound patterns (*n* = 3,887)

Sleep restriction-rebound pattern assignments differed by algorithm. While the overall categorization distribution was similar (e.g., 61.6% versus 64.2% non-restricted sleepers, respectively), only 2,024 of 3,887 (52.1%) participants were assigned the same pattern (Cohen’s kappa = 0.16). **Fig. 3**. shows a stacked bar chart depicting concordance in sleep restriction-rebound pattern, revealing that agreement was best for regular sleep (73%), yet unreliable for restricted sleepers, among whom nearly three-quarters of participants had algorithm-divergent assignments. Overall, 737 participants with *SWaN*-classified sleep patterns were classified by *GGIR* as regular sleep (the reference group for prospective associations with mortality).

**Fig. 3.**
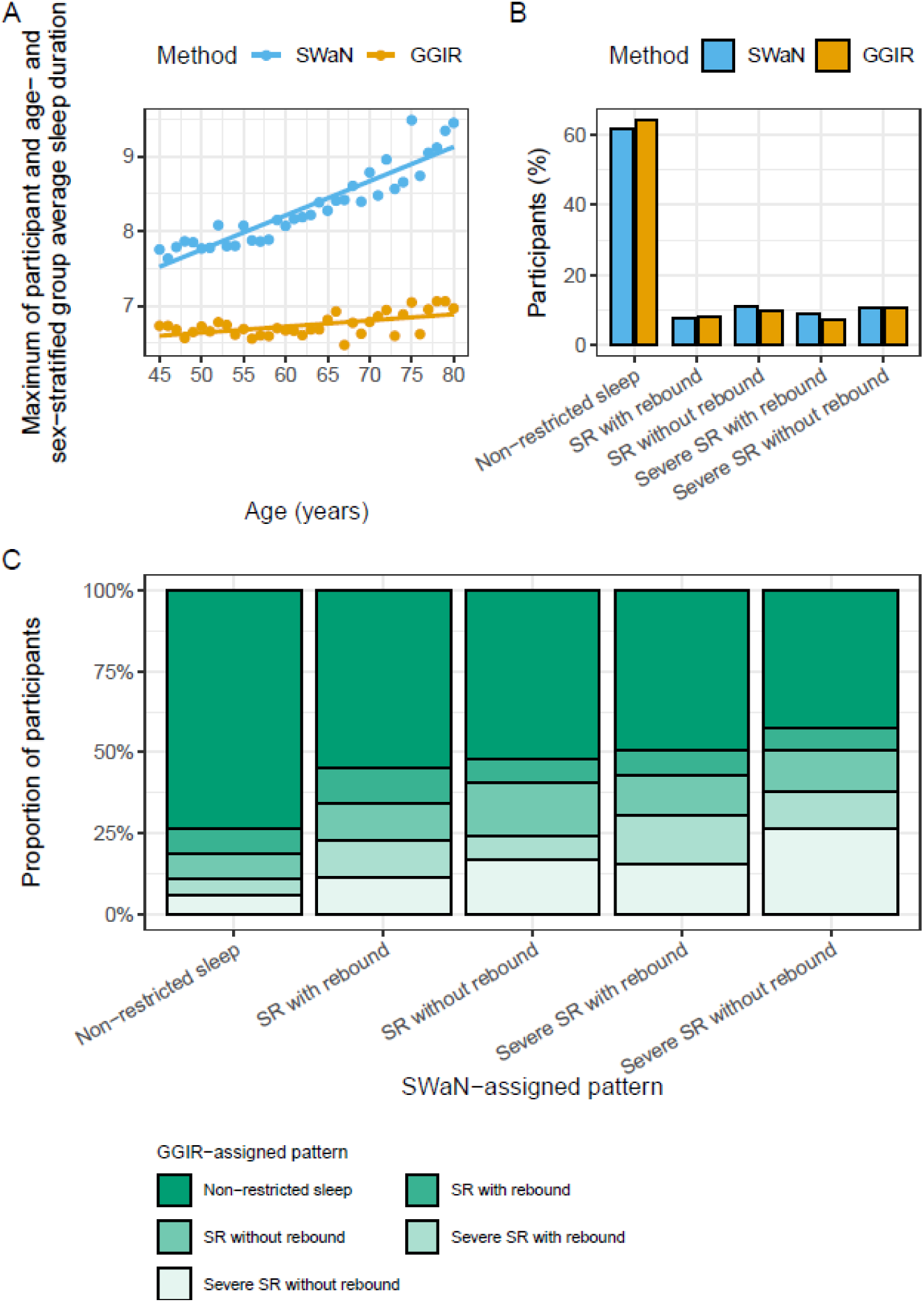
Sleep restriction-rebound patterns among NHANES participants (N = 3,887) from SWaN-classified and GGIR-classified sleep. (A) Maximum of individual and age- and sex-stratified average sleep durations among NHANES participants (N = 3,887) who met all inclusion criteria for both *SWaN*-classified (blue) and *GGIR-*classified (orange) sleep. These values were used to by Li et al.[12] to estimate “sleep need.” **(B)** Percentages of NHANES participants assigned to each sleep restriction-rebound pattern based on *SWaN*-classified (blue) or *GGIR-*classified (orange) sleep. SR stands for sleep restriction. **(C)** Agreement between sleep restriction-rebound pattern based on *SWaN*-classified versus *GGIR-*classified sleep. The x-axis presents each of the *SWaN*-assigned sleep restriction-rebound patterns. The y-axis presents the distribution of *GGIR*-assigned within each *SWaN*-assigned sleep restriction-rebound pattern, distinguished by shade of green. For example, the darkest green, representing *GGIR*-assigned non-restricted sleepers, shows that 73% of *SWaN*-assigned non-restricted sleepers were also *GGIR*-assigned non-restricted sleepers. By comparison, 34% of *SWaN*-assigned severely restricted sleepers without rebound were *GGIR*-assigned non-restricted sleepers.

### Sleep restriction-rebound patterns and mortality associations (*n* = 3,880)

Kaplan-Meier curves (**Fig. 4**.) show that by both algorithms, cumulative incidence of all-cause mortality is highest among participants with severe sleep without rebound. However, regular sleep by *SWaN* exhibits the third-highest mortality, whereas by *GGIR* it exhibits the lowest mortality. Cox proportional hazards regression models revealed algorithmic dependence of the strength and direction of associations between sleep restriction-rebound patterns and all-cause mortality (**Fig. 5**.). Compared with regular sleep, sleep restriction with rebound was associated with a significantly lower rate of mortality by *SWaN* classification (aHR = 0.58 [95% CI = 0.37 to 0.92] *p* = 0.02), whereas the same exposure by *GGIR* classification was associated with directionally higher rate of mortality with non-overlapping confidence intervals (aHR = 1.44 [95% CI = 0.92 to 2.25] *p* = 0.11). Similarly, the strength of the association between severe sleep restriction without rebound and mortality was stronger by *GGIR* than by *SWaN* classification (aHR = 2.39 [95% CI = 1.67 to 3.44] *p* <0.0001 versus aHR = 1.58 [95% CI = 1.03 to 2.42] *p* = 0.04, respectively).

**Fig. 4.**
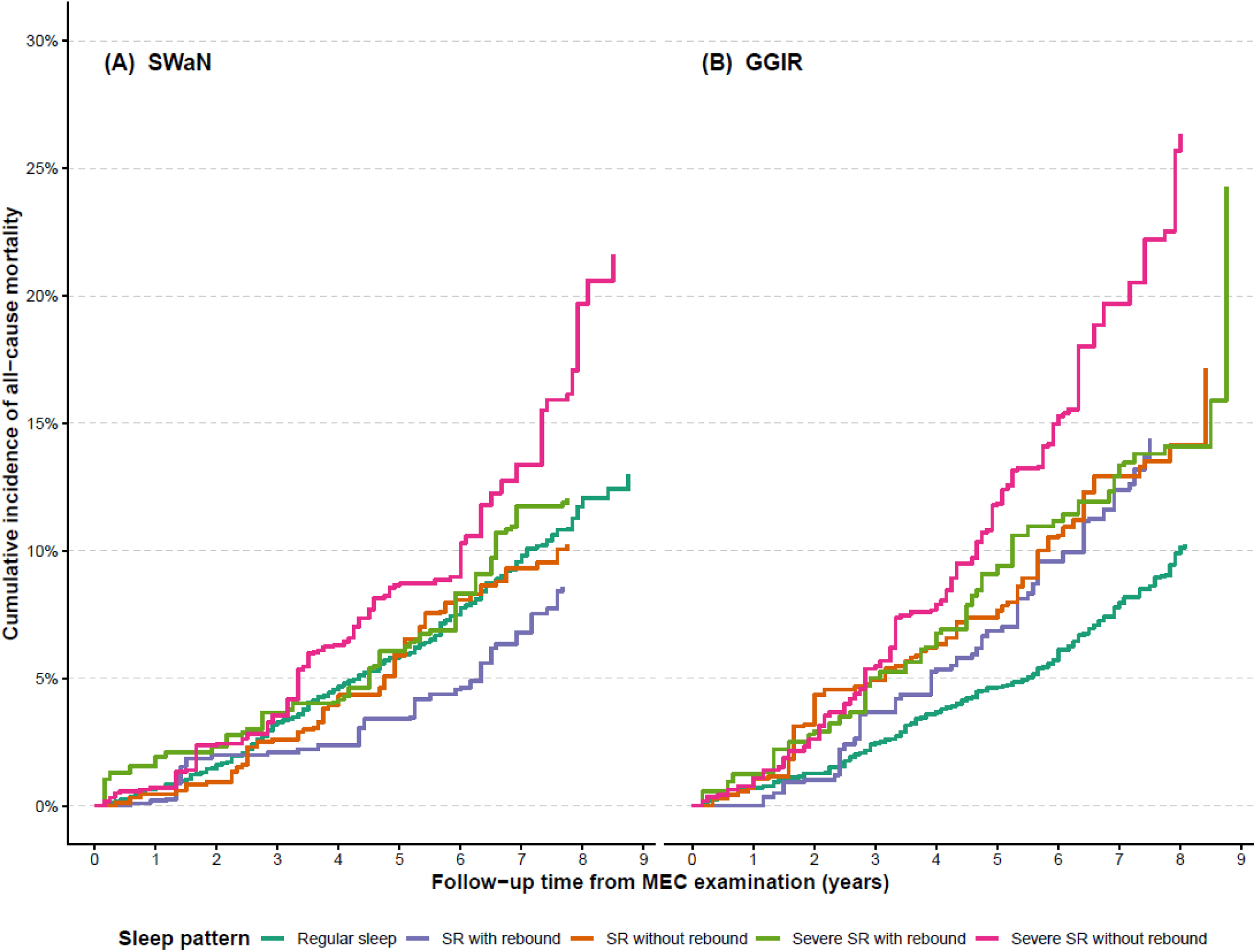
Kaplan-Meier curves showing all-cause mortality stratified by sleep restriction-rebound patterns from *SWaN*-classified and *GGIR*-classified sleep (N = 3,880). Kaplan-Meier curves were created for cumulative incidence of all-cause mortality by sleep restriction-rebound pattern classified by **(A)** *SWaN* and **(B)** *GGIR*. Mortality analyses were weighted following the NHANES Analytic Guidelines.

**Fig. 5.**
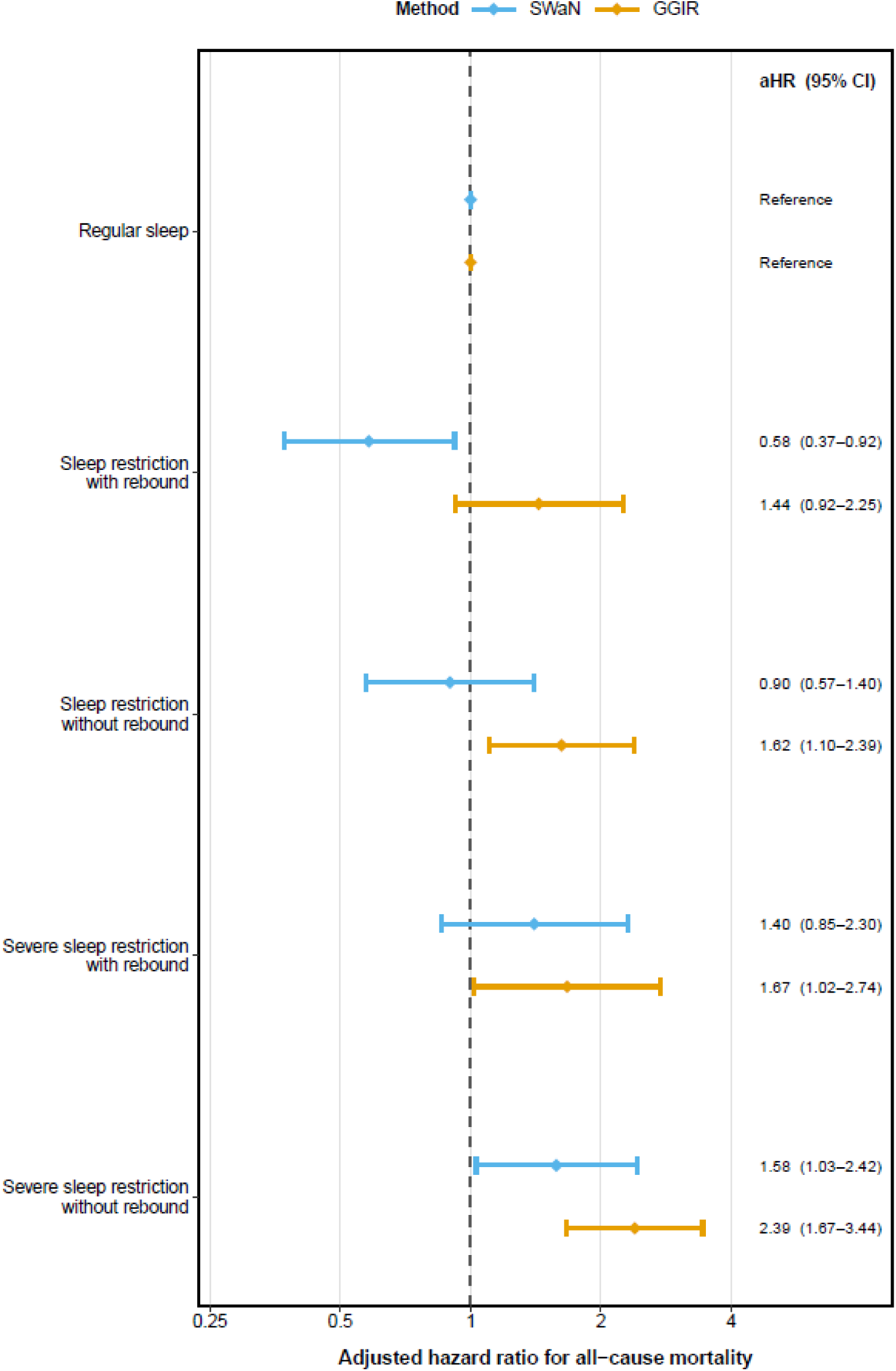
Associations between sleep restriction-rebound patterns and all-cause mortality from SWaN-classified and GGIR-classified sleep (N = 3,880). Forest plots show adjusted hazards ratios (aHRs) and 95% confidence intervals (CIs) for all-cause mortality by sleep restriction-rebound pattern classified by *SWaN* and *GGIR* generated from Cox proportional hazards regression models adjusted for age (continuous, modeled using restricted cubic splines with knots placed at the 10th, 50th, and 90th percentiles), sex, and combined race and ethnicity. Mortality analyses were weighted following the NHANES Analytic Guidelines. Regular sleep is the reference group.

### Cross-classification of sleep restriction-rebound patterns and mortality (*n* = 3,880)

**Fig. 6**. shows a heatmap with a matrix of sleep restriction-rebound patterns by each algorithm and darker shading reflecting higher mortality percentages. As expected, participants classified to regular sleep by both algorithms have lower mortality than those classified to severe sleep restriction without rebound by both algorithms (7.9% versus 19.3%, respectively). However, mortality was relatively low across all participants classified to regular sleep by *GGIR*, regardless of *SWaN* cross-classification (range of mortality percentages = 5.3-11.1%). In contrast, among participants classified to severe sleep without rebound by *GGIR*, mortality percentages exceeded 16% in four of the five cross-classification categories. At the extremes, 16 of 178 (11.1%) participants cross-classified as regular sleep by *GGIR* and severe sleep restriction without rebound by *SWaN* died, compared to 35 of 143 (22.0%) participants cross-classified as regular sleep by *SWaN* and severe sleep restriction without rebound by *GGIR*.

**Fig. 6.**
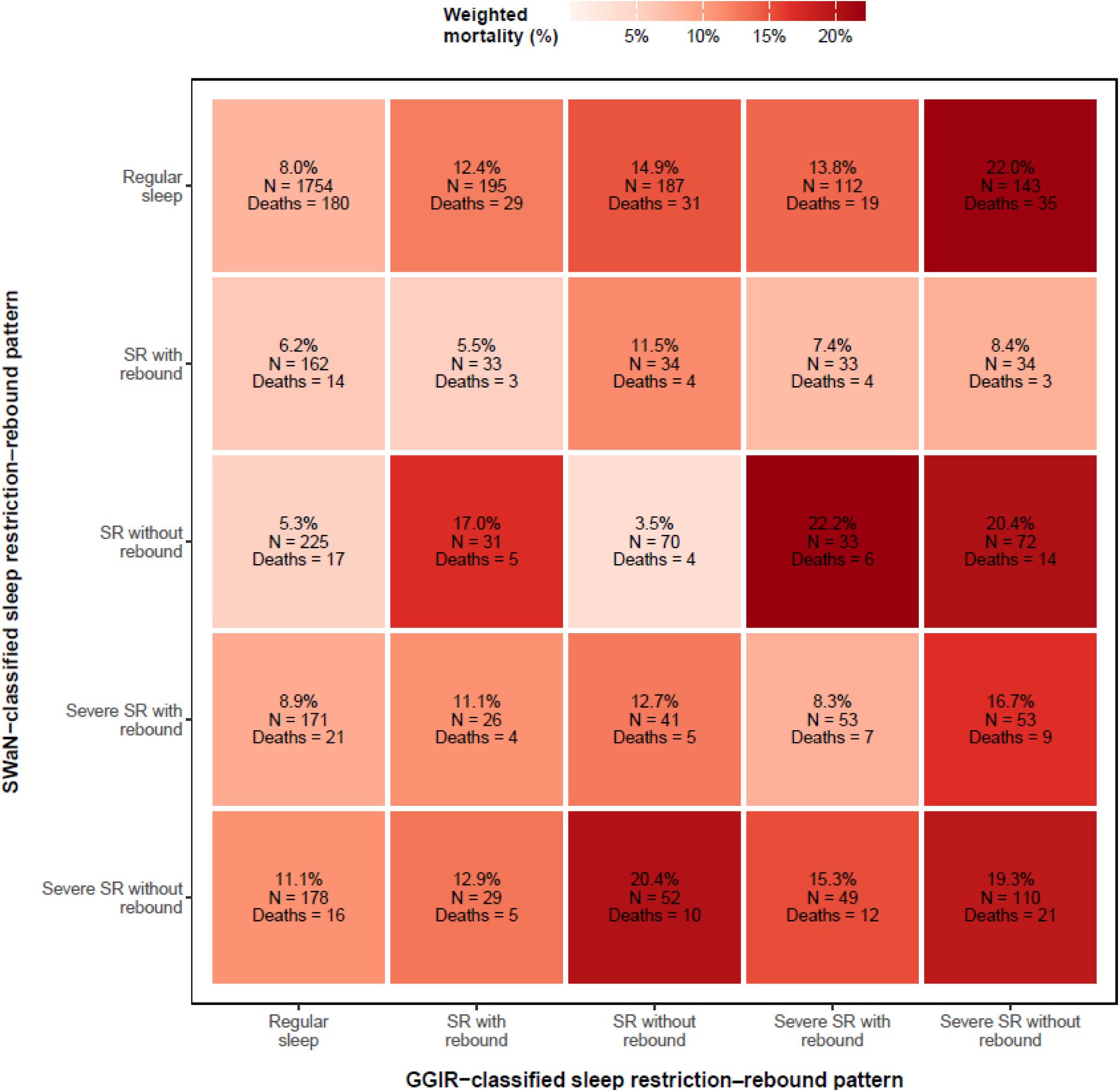
Heatmap of all-cause mortality by cross-classified *SWaN*-classified and *GGIR*-classified sleep restriction-rebound patterns (N = 3,880). Participants are assigned to one cell reflecting combined sleep restriction-rebound patterns assigned by *SWaN* (rows) and *GGIR* (columns). Cells are shaded with darker red corresponding to a higher incidence of mortality. The top left to bottom right diagonal line shows concordant *SWaN* and *GGIR* pattern assignments.

## DISCUSSION

In this comparative methodological analysis of NHANES accelerometer data, the algorithm used to classify sleep and wake produced markedly different results. Re-analyzing accelerometer data from the NHANES replication study by Li et al. [12] using the same algorithm applied to the UK Biobank sample revealed that the surprisingly different sleep durations and sleep-age gradient reported in their study are largely attributable to methodological bias in the CDC-endorsed NHANES algorithm (i.e., misclassification of sleep-wake state) rather than biological or sociocultural reasons. The choice of algorithm also affected which participants met study inclusion criteria, how the primary exposure variable (sleep restriction–rebound patterns) was assigned, and the observed associations with all-cause mortality. When NHANES data were analyzed using the same algorithm as the UK Biobank data, the findings more closely resembled those observed in the UK Biobank sample. These findings suggest that the CDC should reconsider its endorsement of *SWaN*-classified sleep-wake estimates for NHANES accelerometer data. More broadly, for sensor-based digital phenotyping, they underscore the importance of methodological harmonization, rigorous investigation of discrepancies from normative estimates, and transparent reporting of analytic methods.

### Comparison of NHANES sleep with epidemiological and laboratory evidence

Re-classification of NHANES accelerometer data using *GGIR* rather than *SWaN* results in summary sleep statistics and a sleep-age gradient that are both more consistent with epidemiological estimates and biologically plausible. Multiple largescale wearable studies of U.S. adult cohorts other than NHANES report sleep durations lower than those reported by Li et al. [12] and closer to the *GGIR*-classified mean ± SD sleep duration estimate of 6.3 ± 1.3 hours, including sleep durations of 6.5 ± 1.3 hours among 1,736 Multi-Ethnic Study of Atherosclerosis participants [19] and 6.8 ± 0.8 hours among 120,522 commercial FitBit users (with no participants above 10 hours, Jaiswal et al. Fig. 1A.) [20], and a median ± IQR of 6.8 ± 6.2-7.2 hours among *All of Us* participants [9]. These estimates are also closer to the sleep duration of the UK Biobank cohort reported by Li et al. [12] and questionnaire-based sleep assessment of 409,617 US adults and 471,759 UK adults, which found that self-reported sleep duration is similar in both nations (Kocevska et al. Supplementary Table 14) [21].

As Li et al. [12] wrote, the long sleep duration and increasing trend with age is consistent with another analysis of NHANES [22], which is unsurprising because the two groups used similar algorithms to process data made publicly available by NHANES. However, the results stand in contradistinction to well-established population-level reductions in sleep duration with age (e.g., Ohayon et al. Fig. 1A. [23]; Evans et al. Fig. 2. [24]), and to a laboratory study by Klerman and Dijk in which healthy adults aged ≥60 years provided extended 16-hour sleep opportunities exhibited an asymptotically derived maximum sleep capacity of 7.4 ± 0.4 hours per 24 hours, significantly lower than the 8.9 ± 0.4 hours achieved by adults aged 18-35 years [25]. Moreover, in 2015, a multidisciplinary panel reviewed 312 studies to produce NSF recommendations for sleep duration requirements in healthy adults (i.e., sleep need), which decreased with aging, including 7-9 hours among adults aged 18-64 years and 7-8 hours among adults aged ≥65 years [26]. In 2026, 133 new meta-analyses were reviewed and no meta-analyses were contradictory to these sleep duration recommendations [27].

Li et al.’s decision to define sleep need based on accelerometer-derived individual and group average sleep durations resulted in sleep-need values of 8.5-9.5 hours among NHANES adults aged ≥65 years (Li et al. [12] Source Data for Supplementary Fig. 29), well above the range recommended by the NSF [26,27] and beyond the biological maximum capacity for sleep in healthy older adults [25].

According to the Li et al. Source Data [12], NHANES adults of every age ≥70 years averaged implausibly long sleep durations relative to established epidemiological and laboratory estimates. The algorithmically concordant comparison presented here with *GGIR* reinforces that these estimates are attributable to misclassification of sleep-wake state rather than a sample with an unusual sleep-age gradient.

### Implications for NHANES

NHANES should re-evaluate the decision to present *SWaN*-classified sleep-wake data given that the findings are inconsistent with laboratory evidence of maximum biological capacity for sleep among older adults [25] and NSF-recommended healthy sleep durations [26,27]. Such a pattern is unlikely to reflect a true population-level phenomenon generated by probability sampling alone. So long as NHANES maintains and endorses *SWaN*-classified sleep-wake data in its central repository [15], beyond detailed methods, summary sleep statistics should be presented in comparison with alternative algorithms and NSF recommendations [26,27] to ensure researchers are informed of potential methodologically driven sources of unusual sleep patterns. Several papers using *SWaN* [28–30] or other [31–34] Hidden Markov Model (HMM)-based algorithms to classify NHANES accelerometer data have been published, including multiple focused on sleep-age gradients [22,33,34]. This is problematic because some algorithms may be more prone than *GGIR* to classifying low-motion wake as sleep [16,31].

Data processing errors were potentiated by loss of high-resolution data from “idle sleep mode” feature activation for 9.7 ± 4.7 hours per day in NHANES [16], such that less active older adults were non-randomly susceptible to misclassification of low-motion wake as sleep. Future NHANES studies including the 2027-2030 ActiGraph LEAP study should ensure “idle sleep mode” feature is inactivated, as the loss of resolution degrades the ability of all actigraphy processing algorithms to distinguish low-motion wake from sleep. Given that NHANES is a large, multistage probability sample designed to represent the civilian, noninstitutionalized U.S. population, failure to address this potential bias could perpetuate inaccurate population-level estimates of sleep duration and sleep-age gradients.

### Implications of the study by Li *et al*

For Li et al. [12], these findings support within-study algorithmic harmonization, as apparently discrepant fundamental sleep phenotypes between the UK Biobank and NHANES samples were largely resolved by replacing *SWaN*-classified NHANES sleep-wake estimates with *GGIR*-classified sleep. The choice of algorithm was consequential, as only half of participants were assigned to the same sleep restriction-rebound pattern, which was the primary exposure in the study. Most concerningly, nearly three-quarters of participants with a form of sleep restriction differed in pattern assignment by algorithm.

Differences in sleep restriction-rebound pattern assignment affected prospective associations with all-cause mortality. In the original study, Li et al. reported in the UK Biobank sample significantly higher rates of all-cause mortality with all patterns of sleep restriction compared to regular sleep, with the strongest association among individuals with severe sleep restriction without rebound (aHR = 1.68 [95% CI = 1.50 to 1.89] *p* < 0.0001) [12]. In the NHANES replication analysis using *SWaN*, significantly higher rates of all-cause mortality were only observed for severe sleep restriction without rebound, and the point estimate for sleep restriction with rebound was below one, directionally consistent with lower mortality. In contrast, in the re-analysis using *GGIR*, significantly higher rates of all-cause mortality were observed for all patterns of sleep restriction compared to regular sleep except for sleep restriction with rebound, which had a non-significant higher rate (aHR = 1.40 [95% CI = 0.92 to 2.25] *p* = 0.11). These results are both more closely aligned with the UK Biobank analysis and the hypothesis underlying the analysis. Correcting the record is important, as the *SWaN*-classified NHANES analysis could otherwise lead to the erroneous suggestion that sleep restriction with rebound is associated with lower all-cause mortality than regular sleep.

The cross-classification analysis further supports *GGIR*-classified sleep as more epidemiologically coherent. For participants with algorithmic agreement, those with regular sleep had substantially lower mortality than those with severe sleep restriction without rebound (7.9% versus 19.3%, respectively), supporting the expected association between healthier sleep patterns and lower mortality. For participants with algorithmic divergence, this mortality pattern was more consistently aligned with the GGIR-derived classification than with the SWaN-derived classification. Although this observation does not establish that *GGIR* is definitively more accurate than *SWaN*, the totality of analyses suggests that *GGIR* classifications may better distinguish sleep restriction-rebound patterns associated with mortality and may be less susceptible to the misclassification of low-movement wakefulness as sleep. This provides an important epidemiological rationale for prioritizing *GGIR* or algorithms with similarly comparable performance characteristics rather than *SWaN* in analyses of NHANES accelerometer data Fortunately, in this case, using *GGIR* provides increased confidence in the robustness of the findings by Li et al. [12], although there may be cases in which this degree of reclassification would significantly alter interpretations and conclusions. Together, these findings reinforce the importance of within-study consistency in raw accelerometer data processing to reduce cross-cohort methodologically driven differences in sleep.

### Implications for sensor-based digital phenotyping

For sensor-based digital phenotyping, the findings reinforce the value of efforts towards harmonization of methods, establishment and comparison to normative values with rigorous investigation of discrepancies, and transparency in reporting. Sensor-based digital phenotyping depends on long processing pipelines: sensor selection, sampling parameters, minimum wear-time and non-wear criteria, artefact rejection, missing-data handling, and feature definitions, which together transform raw sensor signals into behavioral and physiological features that are combined into phenotypes. Variability at any step can be potentiated to downstream processing, with cross-study comparisons further limited by heterogeneous and insufficiently standardized analytic frameworks and reporting practices [35,36].

Within the fields of sleep and circadian science, such concerns predate the advent and widespread adoption of wearable technologies, as Mrosovsky illustrated in a 1986 commentary that demonstrated how decisions about defining and displaying sleep episodes (including whether prolonged “naps” were counted) could reshape the interpretation of apparent circadian internal desynchronization [37,38]. Shared, open standards that permit comparison across studies and devices while adapting to novel technologies is a priority for the next phase of digital health research to ensure that sensor-based digital phenotypes and their health associations reflect underlying biology rather than methodological and analytic choices [39,40].

### Strengths and Limitations

A key strength of this study is the paired comparison of two algorithms applied to the same raw NHANES accelerometer data, restricted to participants who met quality-control criteria under both methods. Applying less stringent inclusion criteria would likely have increased the observed discrepancies between algorithms. Fortunately, the Li et al. study [12] permitted comparison with an independent cohort of similarly aged adults. Finally, sleep-wake estimates were extended to the sleep restriction-rebound patterns and mortality associations to quantify the implications of discrepant sleep-wake estimates in outcomes research.

The absence of gold-standard validation with polysomnography to establish which algorithm more accurately classified sleep and wake is a limitation. However, *GGIR*’s closer agreement with other estimates and the UK Biobank, combined with established concerns about *SWaN*’s misclassification of low-motion wake as sleep and resulting significant portion of older adults sleeping biologically implausible durations strengthens the case that *SWaN*-derived NHANES estimates warrant caution. Additionally, the analysis used 2011–2014 NHANES accelerometer data and focused on adults aged 45 years or older who met stringent wear-time and quality criteria, and the generalizability to younger participants, other devices, and future NHANES cycles is uncertain.

## Conclusion

Different algorithms applied to the same NHANES accelerometer data produced markedly different sleep duration estimates, highlighting the importance of standardized analytic frameworks and reporting practices in sensor-based health research. Specific to NHANES, the algorithm currently endorsed by the CDC (*SWaN*) resulted in biologically implausible sleep durations among older adults, raising concern for misclassification of low-motion wake as sleep. Using a different algorithm resulted in sleep-wake estimates that were more comparable to an independent cohort (UK Biobank adults) and both self-reported and measured sleep durations from other studies. The current CDC-endorsed NHANES sleep estimates should not be compared across cohorts without accounting for the *SWaN* algorithm. More broadly, transparent, harmonized, and validated processing is essential for reliable sensor-based digital phenotyping.

## Funding

No specific funding was procured to support this study. NHANES is conducted and funded by the National Center for Health Statistics (NCHS), Centers for Disease Control and Prevention (CDC), U.S. Department of Health and Human Services, with support from collaborating federal agencies for specific survey components.

## Author contributions

Conceptualization: M.É.C. Methodology, Investigation & Visualization: M.É.C. Writing—original draft, review & editing: M.É.C.

## Competing interests

The author declares he has no competing interests.

## Data availability

All data used in the analyses presented in this study are publicly available at https://www.cdc.gov/nchs/nhanes/. The *GGIR*-derived sleep-wake estimates are available at https://www.datalumos.org/datalumos/project/240826/version/V3/view?path=/datalumos/240826/fcr:versions/V3/NHANES-Preliminary-Day-Level-Output.csv.

Matthews PhD, Charles E., and United States Department of Health and Human Services. National Institutes of Health. National Cancer Institute. NHANES 2011-2014 Sleep Data: NHANES Preliminary Day Level Output.csv. Ann Arbor, MI: Inter-university Consortium for Political and Social Research [distributor], 2025-12-04. https://doi.org/10.3886/E240826V3-200003

## Notes

### Competing Interest Statement

The authors have declared no competing interest.

### Author Declarations

All data used in the analyses presented in this study are publicly available at https://www.cdc.gov/nchs/nhanes/. The GGIR-derived sleep-wake estimates are available at https://www.datalumos.org/datalumos/project/240826/version/V3/view?path=/datalumos/240826/fcr:versions/V3/NHANES-Preliminary-Day-Level-Output.csv. Matthews PhD, Charles E., and United States Department of Health and Human Services. National Institutes of Health. National Cancer Institute. NHANES 2011-2014 Sleep Data: NHANES Preliminary Day Level Output.csv. Ann Arbor, MI: Inter-university Consortium for Political and Social Research [distributor], 2025-12-04. https://doi.org/10.3886/E240826V3-200003

